# Standardizing Pre-Symptomatic Alzheimer’s Trial Data to OMOP for Scalable and Reproducible Research with Clinical Trial Datasets

**DOI:** 10.64898/2026.12.22.26371139

**Authors:** Haeun Lee, Robert B. Barrett, Sarina Azimian Zavareh, Woo Yeon Park, Benjamin Martin, Milap Nowrangi, Blake E. Dewey, Teri Sippel Schmidt, Paul Nagy

## Abstract

**Objectives:** To develop and validate a framework for transforming longitudinal, multimodal presymptomatic Alzheimer’s disease (AD) trial data into the Observational Health Data Sciences and Informatics Observational Medical Outcomes Partnership (OMOP) Common Data Model (CDM), supporting standardized analyses and interoperable, reproducible research across modalities.

**Materials and Methods:** Data from the Anti-Amyloid Treatment in Asymptomatic Alzheimer’s Disease (A4) trial and Longitudinal Evaluation of Amyloid Risk and Neurodegeneration (LEARN) study were structured in a bespoke data model. An open-source Python-based extract, transform, and load (ETL) pipeline standardized clinical, cognitive, biomarker, and imaging data into OMOP CDM v5.4, incorporating the Medical Imaging CDM (MI-CDM) extension for imaging metadata and quantitative features. Validation assessed structural conformance, data completeness, terminology mapping, field-level accuracy, and analytical concordance with published trial findings.

**Results:** Data from 6,945 participants were transformed into approximately 8.3 million OMOP records. Overall, 94.1% of 2,000+ OMOP Data Quality Dashboard checks passed, with >99.99% source-to-target record retention. Compared with published findings, OMOP-derived analyses yielded Lin’s concordance correlation coefficient of 1.00 for baseline characteristics, an AUROC of 0.87 versus 0.87 for P-tau 217 discrimination of amyloid PET positivity, and longitudinal clinical progression estimates within 3 percentage points.

**Discussion:** Analytic concordance suggests that standardization preserved clinically relevant biomarker and disease-progression information beyond structural data quality. MI-CDM integration of imaging metadata and quantitative features enabled multimodal analyses within a standardized framework.

**Conclusion:** The ETL framework demonstrates the feasibility of integrating multimodal presymptomatic AD trial data into OMOP CDM, supporting interoperability and standardized analytical methods in future clinical research.

## BACKGROUND AND SIGNIFICANCE

Alzheimer disease (AD) is a leading cause of dementia and contributes to the growing global burden of cognitive impairment and disability ^1,2^. The number of people living with dementia worldwide was estimated at 57.4 million in 2019 and is projected to reach 152.8 million by 2050^3^. AD is characterized by progressive pathological changes that can begin years before the onset of clinically apparent cognitive impairment ^4,5^. During the preclinical stage, amyloid-β progressively accumulates in the brain, followed by the spread of tau pathology and often measurable cognitive decline emerges. These early pathological changes highlight the importance of evaluating interventions during the preclinical stage, before the onset of clinically apparent cognitive impairment ^6–8^. Longitudinal studies and clinical trials therefore incorporate complementary biological and clinical assessments to characterize disease progression over time, including repeated cognitive and functional evaluations, fluid biomarkers, amyloid and tau positron emission tomography (PET), and structural magnetic resonance imaging (MRI) ^9–11^. These measurements help characterize how early pathological changes relate to subsequent cognitive decline and inform the evaluation of interventions during the preclinical stage.

Clinical trial datasets, however, are typically organized according to study-specific protocols, with differences in variable definitions, visit schedules, data structures, and coding conventions that complicate their integration with other clinical trials and observational healthcare data ^12–14^. These differences require harmonization to ensure consistent representation of clinical measurements and longitudinal information across datasets. The Observational Medical Outcomes Partnership (OMOP) Common Data Model (CDM) uses common data structures and standardized clinical vocabularies to represent heterogeneous healthcare data ^15,16^. It also enables the use of Observational Health Data Sciences and Informatics (OHDSI) tools for cohort definition, data quality assessment, and reproducible analyses across standardized databases ^16–18^. Conversion of clinical trial data to the OMOP CDM could facilitate interoperability with observational healthcare data and support their integration in future research.

Standardizing longitudinal clinical trial data involves more than mapping variables to common tables and vocabularies. Clinical trials often include composite cognitive measures, derived scores, and research-specific biomarkers that may lack direct equivalents in standard OMOP vocabularies, requiring additional terminology mapping or study-specific concepts ^19–21^. The OMOP data model allows for custom concept terminologies to fit the needs of localized studies. Understanding gaps in the OMOP CDM vocabulary and structural deficits relating to clinical trial data is critical for advancing data model support for various clinical data formats and for supporting interoperable research across heterogenous data formats. Moreover, preserving the temporal relationships among study visits, clinical assessments, and biomarker measurements is also necessary to maintain the longitudinal structure of trial data. The Medical Imaging (MI)-CDM, developed by Park et al., supports the integration of medical imaging data with the OMOP CDM, yet it remains largely unexplored how MI-CDM can be used alongside the OMOP CDM to integrate longitudinal clinical, cognitive, biomarker, and imaging data from clinical trials ^22,23^. This includes DICOM meta data tags describing the imaging acquisition protocols as well as imaging features derived from segmentation algorithms.

Previous studies have demonstrated the feasibility of transforming heterogeneous healthcare databases into OMOP CDM and assessing transformation quality through terminology mapping, source-to-target comparisons, and data quality assessments ^20,24–26^. More recent studies have extended this work to clinical trial and research datasets, including clinical data interchange standards consortium – study data tabulation model (CDISC SDTM) data, and evaluated information loss and consistency of analytical results ^20,25,27^. By using a common data structure, OMOP standardization also allows existing analytical tools to be applied across datasets, potentially making clinical trial data more accessible and useful for broader research. However, it remains unclear whether these transformations adequately preserve longitudinal information, multimodal data relationships, and analytical findings from clinical trials. To address this gap, we developed an extract, transform, and load (ETL) framework to standardize longitudinal clinical, biomarker, and neuroimaging data from the publicly available Anti-Amyloid Treatment in Asymptomatic Alzheimer’s Disease (A4) trial and its companion Longitudinal Evaluation of Amyloid Risk and Neurodegeneration (LEARN) study using OMOP CDM and the MI-CDM extension to support broader research use. We evaluated the transformed data through assessments of structural conformance, source-to-target completeness, terminology mapping coverage, and transformation and relational fidelity. We further assessed analytical reproducibility by comparing selected biomarker associations and longitudinal clinical findings with previously published A4/LEARN results.

## METHODS

### Study design and data sources

This study developed and evaluated a standardized longitudinal dataset integrating clinical, biomarker, and neuroimaging data from the A4 trial and its companion observational study, the LEARN. A4 was a multicenter, phase 3, randomized, double-blinded, placebo-controlled trial evaluating solanezumab in cognitively unimpaired older adults with elevated brain amyloid, whereas its companion observational study, LEARN, enrolled amyloid-negative individuals who otherwise met the A4 screening eligibility criteria ^10^.

Source files covering baseline and longitudinal follow-up assessments over approximately four years were obtained from the A4/LEARN study data repository^28^. The clinical data covered participant demographics, medical and family history, study visits, treatment administration, vital signs, laboratory results, and cognitive and functional assessments, including the Preclinical Alzheimer Cognitive Composite (PACC), Mini-Mental State Examination (MMSE), Clinical Dementia Rating (CDR), and computerized cognitive tests. The dataset also includes biomarker information, such as APOE genotype, plasma phosphorylated tau 217 (p-tau217), and other Alzheimer’s disease-related biomarkers. Neuroimaging data comprised structural MRI, ¹ F-florbetapir amyloid PET, and ¹ F-flortaucipir tau PET for a subset of participants, along with derived regional brain volumes, PET standardized uptake value ratios, and other quantitative imaging measures. Retinal assessments and DICOM-derived acquisition metadata were also included.

### OMOP CDM Model and MI CDM

The OMOP CDM version 5.4 was used to standardize A4/LEARN clinical trial data ^29^. It organizes clinical data, including participant demographics, observation periods, study visits, treatments, procedures, and measurements, into related domain tables using standardized vocabularies. To incorporate neuroimaging and other imaging data, we adopted the MI-CDM extension, which supports the representation of imaging examinations, individual imaging series, and image-derived features and integrates them with the OMOP CDM ^30^.

### ETL pipeline development

#### Concept mapping and terminology standardization

A4/LEARN source variables were mapped to OMOP concepts based on their definitions, clinical context, data types, and intended meaning as outlined in available data dictionaries. Candidate concepts were identified using Athena, the OHDSI vocabulary search platform, across relevant vocabularies, including LOINC, SNOMED CT, CDISC, RxNorm, and UCUM. Ancestor and descendant concepts were also considered to evaluate broader and more specific terminology options and select the concept that most accurately represented each source variable. The vocabulary version used for mapping was v5.0 27-FEB-25 ^31^.

For imaging data, DICOM vocabulary concepts were used to standardize acquisition metadata within the MI-CDM. These concepts were DICOM acquisition attributes from magnetic resonance (MR), positron emission tomography (PT), and ophthalmic photography (OP) series.

Custom concepts were assigned to derived ADNI imaging measures and findings, including regional brain volumes, white matter hyperintensity volumes, amyloid and tau PET standardized uptake value ratios, and retinal imaging measures. A clinician further reviewed the custom concept assignments to ensure clinical appropriateness. The OMOP CDM supports data provenance, so researchers can be aware of which data was derived from machine learning algorithms and which data is coming from source direct clinical systems.

Across clinical and imaging domains, candidate mappings were evaluated for semantic equivalence, clinical specificity, domain compatibility, and consistency with the source variable definition. Population-analysis flags, text-based interpretations from ECG results, and other fields determined unsuitable for mapping to the OMOP CDM were left unmapped. When multiple candidate concepts were available, preference was given to the most specific valid standard concept that preserved the original meaning without introducing unsupported assumptions. Ambiguous mappings and variables without suitable standard concepts were discussed during weekly meetings with a terminology expert, clinical, and informatics experts. Mapping decisions were refined through iterative expert consensus. Custom concepts were documented in the A4_LEARN vocabulary registry, and source-to-concept mappings were maintained in external CSV files to support reproducibility.

#### ETL implementation and data transformation

A Python-based ETL pipeline was developed to convert longitudinal A4/LEARN clinical and imaging data to OMOP CDM version 5.4 and the MI-CDM extension (**Figure 1**). The source data included clinical trial records, derived study datasets, laboratory and biomarker results, quantitative imaging measures, and DICOM-derived imaging metadata. Following terminology standardization, source variables were transformed and populated into the corresponding OMOP CDM tables according to their clinical meaning and target data domain. The OMOP CDM organizes clinical information into standardized domain tables with defined relationships and ETL conventions, while MI-CDM extends this structure to represent imaging examinations and image-derived features.

**Figure 1.** Overview of the A4/LEARN Data Transformation and Validation Framework Abbreviations: CDM, Common Data Model; MI-CDM, Medical Imaging CDM; ETL, extraction, transformation, and loading; OHDSI, Observational Health Data Sciences and Informatics; UCUM, Unified Code for Units of Measure

Specifically, participant demographics were mapped to PERSON, study visits to VISIT_OCCURRENCE, and treatment administration in DRUG_EXPOSURE. Clinical and quantitative measurements, including vital signs, laboratory and electrocardiographic results, cognitive assessments, biomarkers, and quantitative imaging measures, were primarily mapped to MEASUREMENT. In contrast, nonquantitative information, such as lifestyle characteristics, family history, study disposition, and questionnaire responses, was represented in OBSERVATION, while clinically abnormal physical and neurological examination findings were recorded in CONDITION_OCCURRENCE. Imaging examinations were captured in PROCEDURE_OCCURRENCE, with individual imaging series and image-derived features represented in the MI-CDM under IMAGE_OCCURRENCE and IMAGE_FEATURE tables, respectively. Throughout this process, source variables were assigned to the appropriate tables based on the domains of their mapped concepts, following OMOP CDM conventions.

Study visit codes were concatenated to the blinded participant identifiers, creating a unique identifier for each visit. Because the deidentified A4/LEARN data provided event timing primarily as days relative to consent rather than actual calendar dates, participant-specific synthetic consent dates were generated as temporal referent points. Event dates were then calculated by applying the corresponding relative-day values to these reference dates, preserving the sequence and intervals between events within each participant without reconstructing actual calendar dates. To preserve the longitudinal structure of the study data, records across source files were linked using blinded participant identifiers. Study visit codes were used to associate individual clinical events with their corresponding VISIT_OCCURRENCE records where available using a combination of participant and visit code. Events without a matching visit were left unlinked rather than matched by date. Records with a missing source date were dated from their study visit where possible, and records with no resolvable date were excluded and reported. Finally, participant-level OBSERVATION_PERIOD records were constructed using consent and follow-up information to define the longitudinal observation period represented in the transformed data. The code is publicly available on GitHub at https://github.com/hlee110123/A4_OMOP/tree/main.

#### Clinical and imaging data integration

Clinical and imaging data were linked using participant, study visit, and imaging-event identifiers, in alignment with the original MI-CDM design ^23^. Imaging examinations recorded in PROCEDURE_OCCURRENCE were connected to their corresponding series-level records in IMAGE_OCCURRENCE, with each series linked to the participant and visit at which the images were acquired. DICOM-derived acquisition metadata were stored in MEASUREMENT and linked to the source imaging series through measurement_event_id. Similarly, image-derived findings were recorded in IMAGE_FEATURE and linked to their corresponding quantitative measurements, allowing derived results to be traced back to the original imaging series. Together, these relationships connect imaging procedures, source images, and derived imaging features within the longitudinal clinical record.

For quantitative MRI and PET measurements, the corresponding source imaging series were identified using participant identifiers, imaging modality, and acquisition visit information. When available, the acquisition visit code was prioritized to ensure that measurements generated or interpreted after image acquisition remained linked to the imaging series from which they were derived.

### ETL validation and feasibility assessment

Data quality was evaluated using the OHDSI Data Quality Dashboard (DQD) version 2.9.1, which assesses conformance, completeness, and plausibility of OMOP CDM records. In addition, 14 automated checks were implemented to verify the consistency of key ETL outputs including MI-CDM and OMOP-CDM record orphaning, custom concept registration, record duplication, concept missingness, and date range validity. These checks compared the number of PERSON records with unique blinded participants identifiers in the source data; compared VISIT_OCCURRENCE records with eligible source visits, excluding visits marked as not completed; identified visits without corresponding participant records; assessed participant-level OBSERVATION_PERIOD coverage; and compared DRUG_EXPOSURE records with source records documenting completed treatment administrations. These checks serve as regression tests during the development process.

To assess source-to-target completeness and transformation accuracy, eligible source records were compared with their corresponding OMOP records across clinical and imaging domains. Terminology mapping coverage was examined by determining the proportion of source concepts mapped to standard OMOP concepts, A4/LEARN-specific custom concepts, and non-standard concepts. Key clinical values, event dates, measurement units, and relationships between participants and study visits were checked against the source data, along with links between imaging examinations, imaging series, and derived measurements. The transformed dataset cohort was also characterized and compared with original study findings across demographic and baseline clinical information, treatment exposures, cognitive assessments, fluid biomarkers, and quantitative neuroimaging measures ^29,36^. Because population-analytic parameters were not mapped, the original study cohorts reflecting the mITT set (564 treated / 583 untreated) were compared with the randomized set in the OMOP CDM (578 treated / 591 untreated).

### Statistical Analysis

Descriptive statistics were used to summarize participant characteristics, data completeness, terminology mapping coverage, and transformation fidelity. Continuous variables were summarized using means and standard deviations, while categorical variables were summarized using frequencies and percentages, with between-group differences tested through two-sample t tests. To evaluate source-to-target agreement, we calculated record-level retention proportions, field-level agreement rates, and differences between corresponding source and transformed values. For clinical scenario-based validation, biomarker discrimination of amyloid PET positivity was assessed using the area under the receiver operating characteristic curve (AUROC). Associations between biomarker concentrations and amyloid PET Centiloid values, and between plasma p-tau217 and CSF Aβ42/40, were evaluated using Spearman rank correlation coefficients. Clinical progression was assessed using generalized estimating equation models of a non-zero CDR Global score at each visit, with natural cubic splines for time and adjustment for age, education, APOE ε4 carrier status, baseline amyloid burden, treatment, and time-by-treatment interaction, fitted within baseline amyloid tertiles, replicating the published analysis ^10,32,33^. Changes in amyloid burden and cognitive outcomes were evaluated using longitudinal estimates and between-group treatment differences. Finally, analytical concordance was assessed by comparing OMOP-derived estimates with published study results.

## RESULTS

### OMOP CDM conversion results

Data from 6,945 A4/LEARN participants were converted into OMOP CDM version 5.4 and the MI-CDM extension, generating approximately 8.3 million records across nine OMOP tables and two MI-CDM tables (**Table 1)**. The transformed dataset included participant demographics, study visits, treatment administration, medical history, clinical assessment, laboratory results, cognitive and functional measures, and Alzheimer’s disease biomarkers. The MEASUREMENT table contained 5,503,539 records, representing clinical and laboratory measurements, cognitive assessments, fluid biomarkers, and quantitative imaging outcomes. An additional 1,890,872 records were populated in OBSERVATION, covering study-related observations, questionnaire responses, lifestyle characteristics, and other nonquantitative clinical information.

**Table 1.** Summary of A4/LEARN Data Conversion to OMOP CDM and MI-CDM Tables.

| **Data model** | **Table** | **Records, n** | **Description** |
|---|---|---|---|
| **OMOP CDM v5.4** | PERSON | 6,945 | Participant demographics |
|  | OBSERVATION_PERIOD | 6,945 | Participant observation periods |
|  | VISIT_OCCURRENCE | 99,795 | Study visits |
|  | DRUG_EXPOSURE | 74,776 | Study treatment administration |
|  | MEASUREMENT | 5,503,539 | Clinical, cognitive, biomarker, and imaging measurements |
|  | OBSERVATION | 1,890,872 | Questionnaires, lifestyle factors, family history, and study information |
|  | CONDITION_OCCURRENCE | 14,950 | Abnormal physical and neurological examination findings |
|  | PROCEDURE_OCCURRENCE | 16,447 | MRI, PET, and retinal imaging procedures |
|  | DEATH | 23 | Participant deaths recorded in study disposition data |
| **OMOP CDM subtotal** |  | **7,614,292** |  |
| **MI-CDM extension** | IMAGE_OCCURRENCE | 44,322 | Imaging series |
|  | IMAGE_FEATURE | 666,472 | Imaging-derived features linked to measurements |
| **MI-CDM subtotal** |  | **710,794** |  |
| **Total** | **11 tables** | **8,325,086** |  |

OMOP CDM, Observational Medical Outcomes Partnership Common Data Model; MI-CDM, Medical Imaging Common Data Model; MRI, magnetic resonance imaging; PET, positron emission tomography.

The integration of medical imaging data generated 16,447 PROCEDURE_OCCURRENCE records, 44,322 IMAGE_OCCURRENCE records, and 666,472 IMAGE_FEATURE records. Imaging procedures included structural MRI, amyloid PET, tau PET, and other available imaging assessments. The IMAGE_OCCURRENCE table captured individual imaging series, while IMAGE_FEATURE stored image-derived features linked to quantitative measurements, including regional brain volumes and PET standardized uptake value ratios. The resulting dataset organized A4/LEARN clinical and imaging assessment within a common longitudinal structure using OMOP CDM and MI-CDM.

### OMOP Data Quality and Transformation Validation

The DQD assessment included 2,384 checks, of which 1,024 were evaluated for the tables used within the transformed dataset. Among these, 964 (94.1%) passed and 60 (5.9%) failed, resulting in an overall pass rate of 94.1%. Pass rates were highest for conformance (95.3%), followed by completeness (93.6%) and plausibility (88.5%) (**Table 2**). Failed quality checks were reviewed to determine whether ETL processes required revision, and the DQD assessment was repeated until resolvable failures were addressed. The 60 remaining failures comprised of: standard-concept validity checks that were considered not relevant, flagged dates later than the assessment date due to synthetic date anchoring, concepts absent from the loaded vocabulary (CDISC), and derived era tables that were not generated.

**Table 2.** OMOP CDM Data Quality Assessment Results.

| **DQD domain** | **Total checks, N** | **Evaluated, N** | **Passed, N** | **Failed, N** | **Pass rate, %** |
|---|---|---|---|---|---|
| Conformance | 1,069 | 666 | 635 | 31 | 95.3 |
| Completeness | 502 | 236 | 221 | 15 | 93.6 |
| Plausibility | 813 | 122 | 108 | 14 | 88.5 |
| **Overall** | **2,384** | **1,024** | **964** | **60** | **94.1** |

#### Source-to-target Comparison and Terminology Coverage

Source-to-target comparison showed that 597,339 of 597,360 eligible source records were converted to the OMOP CDM, corresponding to an overall conversion rate of 99.996% (**Table 3**). Record counts were identical for participants, completed study visits, PACC scores, amyloid and tau PET SUVR measurements, amyloid-β biomarker, and Roche biomarkers. The 21 records not converted comprised 20 plasma p-tau217 results above the upper limit of quantification, which were flagged by the laboratory as not reportable and excluded by design, and one treatment administration with no resolvable date.

**Table 3.** ETL validation results for A4/LEARN data standardized to the OMOP CDM.

| **A. Source-to-target record count comparison** | **Data component** | **Eligible source records, N** | **OMOP records, N** | **Target-to-source ratio, %** |
|---|---|---|---|---|
|  | Participants | 6,945 | 6,945 | 100 |
|  | Completed study visits | 99,795 | 99,795 | 100 |
|  | Treatment administrations | 74,777 | 74,776 | 99.999 |
|  | PACC scores | 26,451 | 26,451 | 100 |
|  | Amyloid PET SUVR | 45,960 | 45,960 | 100 |
|  | Tau PET SUVR | 295,296 | 295,296 | 100 |
|  | Amyloid-β biomarkers | 30,303 | 30,303 | 100 |
|  | Plasma p-tau217 | 4,417 | 4,397 | 99.547 |
|  | Roche biomarkers | 13,416 | 13,416 | 100 |
|  | **Overall** | **597,360** | **597,339** | **99.996** |
| **B. Terminology coverage** | **OMOP domain** | **Standard, N (%)** | **Custom, N (%)** | **Nonstandard, N (%)** |
|  | Drug | 74,776 (100) | 0 (0) | 0 (0) |
|  | Condition | 14,950 (100) | 0 (0) | 0 (0) |
|  | Measurement | 1,023,921 (23.9) | 2,375,042 (55.5) | 877,240 (20.5) |
|  | Procedure | 15,892 (100) | 0 (0) | 0 (0) |
|  | **Overall** | **1,129,539 (25.8)** | **2,375,042 (54.2)** | **877,240 (20.0)** |
| **C. Validation component** | **Eligible records, N** | **Matched records, N** | **Concordant records, N** | **Agreement, %** |
| Participant identifier preservation□ | 6,945 | 6,945 | 6,945 | 100 |
| Visit-to-participant linkage□ | 99,795 | 99,795 | 99,795 | 100 |

□ Participant identifier preservation was evaluated by comparing unique source participant identifiers with those represented in the OMOP PERSON table.
□ Visit-to-participant linkage was evaluated among uniquely paired completed study visits using participant and study visit identifiers.

Of the 4,381,821 primary terminology mapping events evaluated, 1,129,539 (25.8%) were mapped to valid standard OMOP concepts and 2,375,042 (54.2%) to A4/LEARN-specific custom concepts, with a combined coverage of 80.0%. The remaining 877,240 events (20.0%) were mapped to nonstandard CDISC concepts, including MMSE items, CDR domains, and ADL-PQ items. Standard OMOP concepts covered all drug, condition, and procedure mapping events, with drug records mapped to RxNorm (50.6%) and RxNorm Extension (49.4%) and condition records to SNOMED CT. Within the Measurement domain, custom concepts were more frequently used than standard concepts (55.5% vs. 23.9%). These concepts included computerized cognitive battery tasks, imaging-derived regional measures, questionnaire items, and composite cognitive scores (**Supplementary Table 1**).

#### Clinical and Imaging Data Linkage

All 6,945 participant identifiers were preserved, and all 99,795 completed study visits were linked to the same participants in the source and OMOP data (**Table 3**). No primary key violations or invalid participant references were identified across the evaluated OMOP CDM and MI-CDM tables. The proportion of records linked to study visit ranged from 92.5% in the MEASUREMENT table to 99.9% in the DRUG_EXPOSURE table. Where visit identifiers were available, all records were linked to valid visits belonging to the same participant. All 666,439 imaging feature records were also linked to valid imaging events for the corresponding participants (**Supplementary Table 2**).

#### Analytical fidelity: comparison with published A4/LEARN findings

OMOP-derived analyses were compared with previously published A4/LEARN findings to assess the consistency of key clinical and biomarker outcomes after data transformation. Comparison of 52 baseline summary statistics across the two treatment arms showed close agreement (**Supplementary Table 3**), although the OMOP analysis included the full randomized population, whereas the published analysis used a modified intention-to-treat population (**Table 4**). Plasma p-tau 217 showed an AUROC of 0.87 for identifying amyloid PET positivity at a threshold of 20 Centiloids, compared with 0.87 in the published analysis. Similarly, the correlation between plasma p-tau 217 and amyloid burden was identical to the published estimate (Spearman p = 0.73 vs. 0.73 [95%CI, 0.71-0.75]).

**Table 4.**
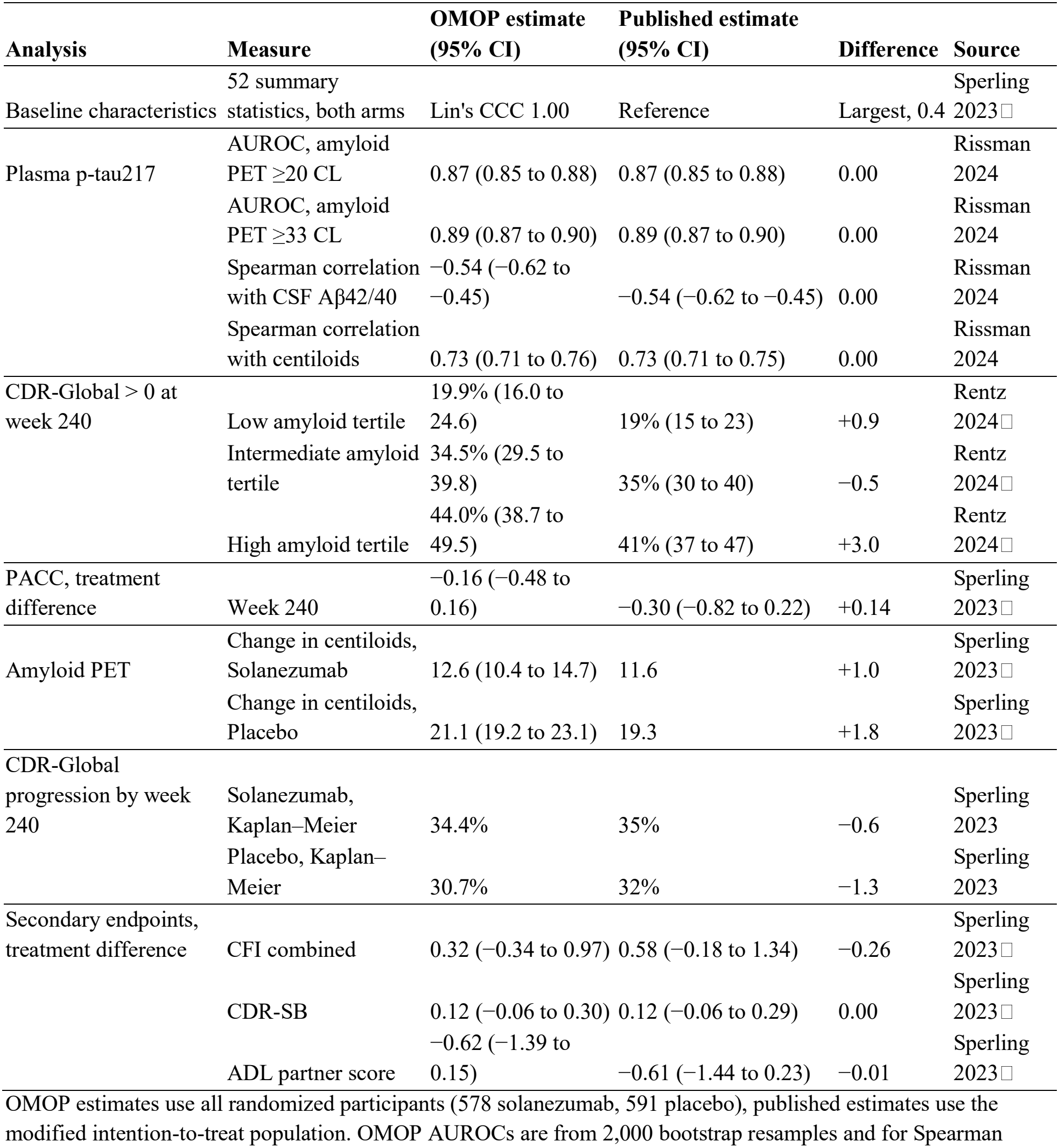
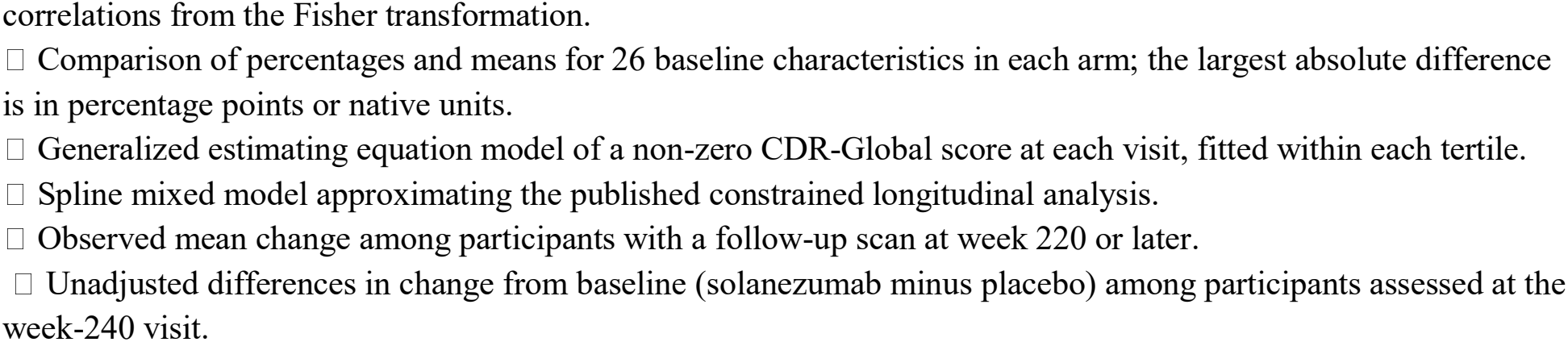
Analytical concordance between OMOP-derived estimates and published A4/LEARN findings.

Longitudinal analyses also showed similar patterns of clinical progression and cognitive outcomes (**Figure 2**). At week 240, the modeled probabilities of a non-zero CDR score across increasing baseline amyloid tertiles were 19.9%, 34.5%, and 44.0% in the OMOP analysis, compared with published estimates of 19%, 35%, and 41%, respectively, with a maximum absolute difference of 3.0 percentage points. The estimated solanezumab treatment effect on the PACC was – 0.16 (95% CI, -0.48 to 0.16), compared with –0.30 (95% CI, -0.82 to 0.22) in the published analysis. Detailed comparisons are presented in **Table 4 and Figure 2**.

**Figure 2.** Longitudinal findings reproduced from the OMOP-transformed data. (A) Modeled probability of a non-zero CDR-Global score by baseline amyloid tertile among randomized participants during the double-blind period, estimated with generalized estimating equation models fitted within each tertile. Points are observed proportions at scheduled visits, and diamonds are the published model-based estimates at week 240 with their 95% CIs. (B) Mean change in PACC from baseline by treatment group. The week-240 treatment difference is derived from a spline mixed model, with corresponding 95% CIs. Shaded bands represent 95% CIs.

AUROC, area under the receiver operating characteristic curve; CCC, concordance correlation coefficient; CDR, Clinical Dementia Rating; CDR-SB, CDR Sum of Boxes; CFI, Cognitive Function Index; ADL, activities of daily living; CL, Centiloids; CSF, cerebrospinal fluid; PACC, Preclinical Alzheimer Cognitive Composite; PET, positron emission tomography.

## DISCUSSION

In this study, we transformed longitudinal clinical, biomarker, and neuroimaging data from A4/LEARN into the OMOP CDM and extended MI-CDM. Our findings demonstrate the feasibility of representing multimodal clinical trial data within a common data model, while preserving source data, participant-visit relationships, and the reproducibility of selected clinical analyses.

To assess the integrity of the OMOP-translated dataset, this study evaluated both the quality of the data, as well as the analytic fidelity through concordance with previously published findings. Source-to-target comparisons showed high completeness and agreement across selected transformed clinical values, reconstructed dates, and longitudinal relationships. Analyses using the OMOP dataset produced results similar to previously published A4/LEARN findings for biomarker associations, longitudinal clinical outcomes, and treatment-group differences. We considered these necessary controls for determining the fitness of this dataset for secondary research and potential network studies, as data quality checks alone may not capture whether there is practical coverage of data elements for study execution.

Two distinct challenges emerged during the standardization of A4/LEARN data: gaps in standardized terminology and limitations in data representation within the OMOP CDM. When an appropriate standardized concept was unavailable, custom A4/LEARN concepts were needed to preserve the specificity of the original variables. Cognitive assessments comprised many cases necessitating custom concepts, where assessments were often study-specific, typical of clinical trials investigating novel assessment methods alongside therapeutic interventions. Moreover, custom concepts were used to retain additional measurement and instrument-level context, such as assay methods, specimen types, and assessment form versions. These contextual details are critical to supporting utilization of clinical trial data, enabling researchers to determine both relevant instrument construct information and to align datasets re-using those instruments to the appropriate version. Similarly, imaging-derived metrics may require additional information regarding the imaging modality, anatomical region, measurement method, or processing procedure to preserve provenance for the measurement.

A separate challenge arises when appropriate standardized concepts exist but do not fully capture the context in which data were collected, such as assessment methods, study visits, or imaging acquisition details. In these cases, additional ETL or data model extensions, such as the MI-CDM, may be necessary to preserve the original meaning of the data. Together, these challenges highlight the tension between semantic interoperability and information preservation in the standardization of research data. Effective data standardization requires not only identifying equivalent concepts but also ensuring that contextual elements of findings are adequately represented. Maintaining transparent mapping decisions, documenting study-specific concepts, and preserving data provenance are therefore essential for supporting reproducibility and future cross-study comparisons.

Representing trial design in the OMOP CDM required decisions that the model may not prescribe. We stored treatment assignment as an observation, and randomization, consent, completion, and discontinuation as dated observations. These concepts used standard SNOMED CT and LOINC concepts where they existed and otherwise used custom concepts. These choices meant that every analysis in this study, including the identification of the modified intention-to-treat population, time from randomization, and treatment-group comparisons, could be run without requiring the joining of source datasets. Participants who were screened but not randomized were also retained, so screening-based cohorts remain available. Network studies seeking to use clinical trial data would benefit from developing an agreed convention for these study parameters: a standard representation of arm assignment, an explicit index event feature to serve as time zero, and a method for representing discrete protocol visits. The approach used here serves as a reference point, such that investigators may reuse and/or build on the design of this study.

There are several limitations to this study. First, the ETL pipeline was developed and evaluated using A4/LEARN data, and its applicability to other clinical trials with different study protocols, data structures, and imaging acquisition procedures remains to be established. Second, semantic equivalence between source variables and candidate concepts was judged by expert consensus as a best fit. These judgments are partly subjective, and suitable standard concepts may have been overlooked. Third, the DQD assessment focused on conventional OMOP tables, while source-to-target comparisons were restricted to selected critical fields and matched records. Therefore, these evaluations did not establish complete transformation fidelity across all clinical and imaging data elements. The shared A4/LEARN data used here include no concomitant-medication or adverse-event records, and conditions are limited to examination findings. Moreover, raw image files were not processed.

## CONCLUSION

In this study, we developed an open-source ETL framework to integrate longitudinal clinical, biomarker, and neuroimaging data from the A4/LEARN studies into OMOP CDM and the MI-CDM extension, demonstrating the feasibility of representing deeply phenotyped clinical trial data within a standardized and analyzable framework. Complementary validation of data quality, source-data preservation, terminology mapping, relational fidelity, and reproducibility of published clinical and biomarker findings showed that the transformed data can support downstream analyses while preserving key analytical relationships, providing a foundation for reuse and interoperability with other OMOP-based data sources. Moreover, this study highlights key challenges in conversion of clinical trial data to a CDM and thus opportunities for future work, specifically in: terminology gaps, the need for study-specific concepts, and evaluation of clinical trial data and primary data collection. This study underscores that structural conformance alone is insufficient to establish transformation fidelity or generalizability. Future work should further develop terminology usage for clinical trials, strengthen validation of imaging-series and derived-feature linkages, and assess cross-dataset analyses combining standardized trial data with external observational cohorts.

## Data Availability

All data produced in the present study are available upon reasonable request to the authors

## Acknowledgements

The A4 Study was a secondary prevention trial in preclinical Alzheimer’s disease, aiming to slow cognitive decline associated with brain amyloid accumulation in clinically normal older individuals. The A4 Study was funded by a public-private-philanthropic partnership, including funding from the National Institutes of Health-National Institute on Aging, Eli Lilly and Company, Alzheimer’s Association, Accelerating Medicines Partnership, GHR Foundation, an anonymous foundation, and additional private donors, with in-kind support from Avid Radiopharmaceuticals, Cogstate, Albert Einstein College of Medicine and the Foundation for Neurologic Diseases. The companion observational Longitudinal Evaluation of Amyloid Risk and Neurodegeneration (LEARN) Study was funded by the Alzheimer’s Association and GHR Foundation. The A4 and LEARN Studies were led by Dr. Reisa Sperling at Brigham and Women’s Hospital, Harvard Medical School, and Dr. Paul Aisen at the Alzheimer’s Therapeutic Research Institute (ATRI) at the University of Southern California. The A4 and LEARN Studies were coordinated by ATRI at the University of Southern California, and the data are made available under the auspices of Alzheimer’s Clinical Trial Consortium through the Global Research & Imaging Platform (GRIP). The complete A4 Study Team list is available on: https://www.actcinfo.org/a4-study-team-lists/. We would like to acknowledge the dedication of the study participants and their study partners who made the A4 and LEARN Studies possible. We gratefully acknowledge funding and support from Gates Ventures and the Global Research and Imaging Platform (GRIP).

